# Income inequality affects the lung cancer treatment journey: Evidence from Durvalumab in the Netherlands

**DOI:** 10.64898/2026.12.28.26371607

**Authors:** Dimitris Katsimpokis, Giovanni Cinà, Julia D’Hooghe, Maarten Bijlsma, Anouk Eijkelboom

**Affiliations:** Department of Research and Development, Netherlands Comprehensive Cancer Organisation (IKNL), Utrecht, the Netherlands; Department of Medical Informatics, Amsterdam University Medical Center (Amsterdam UMC), Amsterdam, the Netherlands; Institute for Logic, Language and Computation, University of Amsterdam, Amsterdam, the Netherlands; Department of Pulmonology, Onze Lieve Vrouwen Gasthuis, Oosterpark 9, 1091 AC Amsterdam, The Netherlands; Department of PharmacoTherapy, -Epidemiology, and -Economics (PTEE), Groningen Research Institute of Pharmacy, University of Groningen, the Netherlands

**Keywords:** non-small cell lung cancer, Durvalumab, socioeconomic status, income inequality, causal mediation, Bayesian parametric g-formula

## Abstract

**Background and Objectives:** Prior research has shown that lower income patients with stage III nonsmall cell lung cancer (NSCLC) less frequently received the recommended immunotherapy treatment in the Netherlands (durvalumab). However, it remains unclear at which stages of the treatment pathway, from diagnosis up to the reception of the immunotherapy, this effect emerges.

**Methods:** We investigated income-related differences among patients diagnosed with unresectable stage III NSCLC from 2019 to 2024. The recommended treatment pathway for this population was chemoradiotherapy followed by durvalumab. We used data from the Netherlands Cancer Registry (n = 9584). We used a Bayesian parametric g-formula to estimate Risk Ratios and Restricted Mean Square Times for three income groups (lower, medium and higher earners) and compare them under hypothetical income interventions, after accounting for confounding and competing risk of death.

**Results:** Results showed that medium and higher income earners received about 11% more durvalumab than lower earners. This income effect stems almost equally in part from chemoradiotherapy completion (a prerequisite for durvalumab eligibility) and durvalumab reception after completion of chemoradiotherapy. The income effect appears stable over diagnosis years. Secondary analyses show variation in the type of treatment hospital, but no effect of distance to the closest available therapy center.

**Conclusion:** Overall, these results reiterate the finding that income plays a role in receiving advanced immunotherapy in the Netherlands, in spite of it being covered by the national insurance package. Public heath policy should target socioeconomic disparities in healthcare.

## 1. Introduction

Globally, income-based differences in cancer patients have been found to permeate all aspects of the lung cancer cancer journey, from incidence, diagnosis and treatment, up to death. (1–5) In a country with a universal healthcare system, such as the Netherlands, access to oncological treatment is expected to be equal across socioeconomic groups in principle. However, income differences have also been reported in the Netherlands for a series of cancers. (6)

A recent study showed that higher-income patients with stage III NSCLC were more likely to receive chemoradiation (vs. no chemoradiation) compared to those with a lower income. (7) Chemoradiation is a prerequisite for more advanced therapies, such as Durvalumab, according to the medical guidelines. Durvalumab after chemoradiotherapy has been shown to improve five-year overall survival (8,9), and is therefore recommended for patients with unresectable stage III Non-small cell lung cancer (NSCLC). (10) Hence, income-related differences in Durvalumab reception may be mediated by the chance of receiving chemoradiation. In addition, previous research showed that patients treated with concurrent chemoradiotherapy received more often Durvalumab compared to those with sequential chemoradiotherapy. (11) Additionally, factors such as patient fragility, health illiteracy, travel distance, social support and patient preferences could contribute to differences in care.

The present study aims to extend previous work by examining the role of income across the entire treatment pathway of patients with stage III NSCLC with the parametric g-formula. Specifically, we assess whether income is associated with receipt of chemoradiation and subsequent Durvalumab, and whether these associations are explained by patient-, tumor-and hospital-related factors, treatment timing, radiotherapy strategy, and travel distance. This provides a more comprehensive understanding of where income-related inequalities arise during the treatment journey of patients.

## 2. Data and Methods

### 2.1 Data source

This retrospective cohort study used data from the Netherlands Cancer Registry (NCR). The NCR is nationwide since 1989 and contains information on all diagnosed malignancies in Dutch residents. The registration process begins with automated notification from all Dutch pathology laboratories, supplemented with notifications from electronic hospital systems and databases. Additional data on patient and tumor characteristics (including stage) as well as treatment are directly collected from hospital’s medical records and registered in the NCR by trained data managers.

### 2.2 Study population

We included patients diagnosed with clinical stage III NSCLC in 2019 – 2024 (n = 14,887). Patients were excluded if they: 1) had a history of lung cancer (n = 436), 2) were diagnosed with a distant metastasis up to 30 days after NSCLC diagnosis (n = 142), 3) had a synchronous tumor (n = 212), 4) were diagnosed with a sulcus superior tumor (n = 384), 5) were treated with surgery (n = 1,725), 6) were diagnosed or treated abroad (n = 23), 7) had a missing performance status (n = 2,267), or 8) had a missing income (n = 90).

### 2.3 Outcome

The primary outcome of this study is time-to-Durvalumab (weeks) since diagnosis. Death can occur prior to it, which constitutes a competing risk.

### 2.4 Mediators

Chemotherapy and radiotherapy were considered mediators of receiving durvalumab because medical guidelines require completion of chemoradiotherapy as a prerequisite for Durvalumab eligibility. (10) An additional (non-longitudinal) mediator was whether a patient received immunotherapy treatment prior to durvalumab.

### 2.5 Exposures

The primary exposure is income. Income was geographically based since the patients 6-digit postal code at the time of diagnosis was used as a proxy for personal income (which was not available due to privacy reasons). For each postal code, data on the net median household income in 2019 was provided by Statistics Netherlands at an aggregated level. Each postal code covered an average of 17 households, and the median household income was standardized for the size and the composition of the households. Net median household annual income was divided into low (0–40^th^ percentile of the entire Dutch population), intermediate (40^th^ –60^th^ percentile) or high (60^th^ –100^th^ percentile) income categories.

Secondary exposures include, firstly, driving distance to the closest hospital providing chemotherapy, radiotherapy and or durvalumab. Driving distance was calculated for each patient as the distance (in km) from the patient’s postal code at diagnosis to the hospital where the chemotherapy, radiotherapy or Durvalumab was administered. For those patients, driving distance was calculated to the hospital to which the hospital of diagnosis usually refers patients for the respective treatment. If a hospital had multiple locations, the nearest location was used.

Another secondary exposure was the type of hospital of first contact (academic, general or teaching hospital clinical).

### 2.6 Confounders

Confounders included age, gender, WHO performance status, time of diagnosis (categorized as first or second half of each calendar year). These were all measured at baseline only. Hospital of first contact was considered a clustered (hierarchical) confounder. Confounding due to ALK/EGFR mutations was considered only for the outcome (and not mediator) variables. A table of all variables can be found in the Appendix.

### 2.7 Causal mediation analysis

We performed a causal mediation analysis, using the parametric g-formula (REF). (12,13) The goal of the analysis was to calculate the total effect of income on receiving Durvalumab. The total effect can be decomposed to the direct and the indirect effect. The direct effect is the direct effect of the exposure on the outcome, without influence of the mediators. The indirect effect is the effect the exposure has on the outcome only through the mediators, such as through the receipt of chemoradiation (income influence the chance of receiving chemoradiation, which influences the chance of receiving Durvalumab). To do total effect decomposition, we first assumed a directed acyclic graph (DAG) of the causal relationships (Figure 2). Secondly, we fitted a set of statistical models to estimate the dynamic treatment process. Thirdly, we determined a set of counterfactual comparisons that would allow us to distinguish the direct from the indirect effect of income. Fourthly, we used the fitted statistical models to perform a statistical simulation of these scenarios.

**Figure 2.**
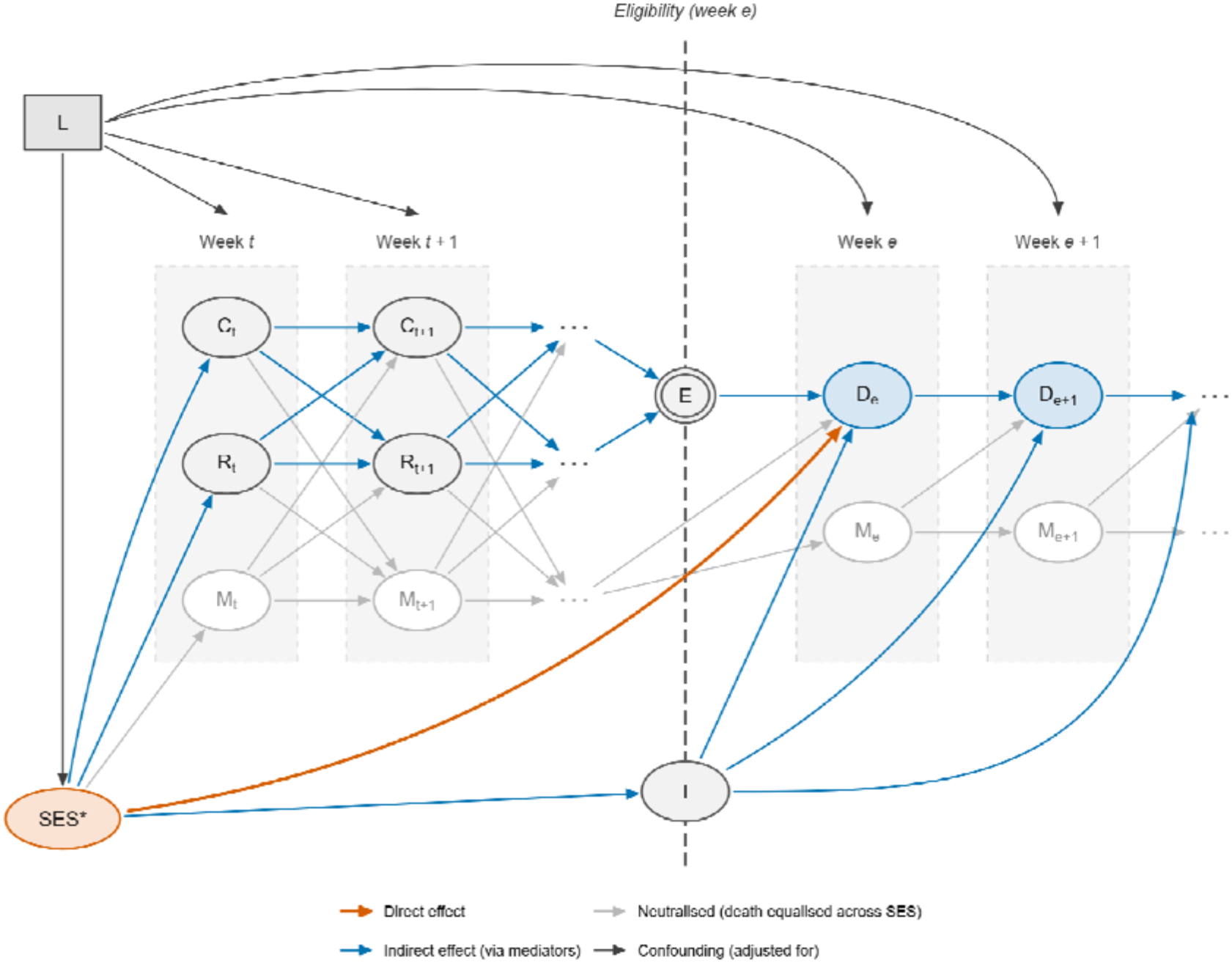
Directed Acyclic Graph (DAG) of the income (at baseline) exposure throughout the lung cancer treatment path. “C” stands for “Chemotherapy”, “R” for “Radiotherapy”, “M” for “Mortality”, “I” for immunotherapies prior to Durvalumab eligibility, “L” for baseline confounders and “D” for “Durvalumab”. “t” and “e” indicates one week time. Node “E” indicates the deterministic Durvalumab eligibility rule. (14) *income affects all nodes across time (except L), but drawn here only at time points t and e for brevity.

#### 2.7.1 Statistical models

We fitted four logistic regression models with weekly time-varying covariates to estimate the processes of the patient journey: one for receiving chemotherapy and one for receiving radiotherapy, one for the outcome variable (i.e., receiving Durvalumab) and one for mortality (as a competing risk to Durvalumab). These models estimated if a patient had their respective modelled outcome each week of follow-up until death or received Durvalumab. A logistic regression model for additional immunotherapies prior to eligibility was independent of time and was estimated at the time of Durvalumab eligibility.

All models included the same set of confounders at baseline, random intercepts for hospitals, the income (primary) exposure and the hospital type (secondary) exposure. The chemotherapy, radiotherapy, and durvalumab models also included travel distance (secondary exposure) to the respective treatment hospital. These three models additionally had income-distance as well as income-incidence-time interactions. EGFR/ALK status and prior immunotherapy were included only as input to the Durvalumab model. Additionally, to the exposures and confounders mentioned above, treatment history variables were added to model treatment time dynamics (such as how many weeks each treatment episode lasted, how many weeks it took the first treatment to start).

Mediator models were fitted to all patients, while the outcome model was fitted only to those (subset of) patients that became eligible for Durvalumab. We defined eligibility as the time of completion of at least one block of both chemotherapy and radiotherapy, following medical guidelines. Detailed model equations can be found in the Appendix.

#### 2.7.2 Total Effect estimation

To calculate the Total Effect (TE) of income on time to Durvalumab, firstly, we created worlds in which everybody had “lower”, “medium” or “higher” income, respectively, wherever the income exposure appeared in the treatment trajectory. Then, we compared outcomes in these hypothetical worlds to each other. These comparisons reveal the effect of income across the whole treatment trajectory.

#### 2.7.3 Total effect decomposition

To determine the direct effect (DE) of income on time to Durvalumab, that is its effect not via the mediators, we followed the definitions of (15) to calculate the “Pure DE”. To do so, we created hypothetical worlds in which all patients had “lower”, “medium” or “higher” income only after Durvalumab eligibility, while keeping income at baseline to a fixed income level. As before, we compared these hypothetical worlds to each other: e.g. the “low” income vs. “high” income world after eligibility, while keeping the income level of the mediators to that of the “high” SES in both these two worlds. This answer the question “What is the effect of dropping the income from high to low for patients that had the same income all the way up to Durvalumab eligibility?” For technical definitions of all counterfactual interventions see appendix. The DE is the effect of income that remains after the part of the effect of income that makes patients more or less quickly eligible for Durvalumab is removed. All comparisons are presented in the Appendix in detail.

#### 2.7.4 Competing risk of death

Since mortality can vary due to income, we removed the effect of differential mortality by income by fixing income to “high” specifically when simulating the risk of death for each patient in all counterfactual analyses. (cf. Figure 2).

#### 2.7.5 Statistical Estimands

We expressed comparisons of these hypothetical worlds in terms of Risk Ratios (RR) and difference in Restricted Mean Survival Times (RMSTs) based on the time-to-Durvalumab since diagnosis. We also reported Hazard Ratios in the Appendix.

For the mediator models, follow-up started at diagnosis and ended at the maximum observed eligibility time. For the outcome model, follow-up started at the time of eligibility and ended at the maximum observed Durvalumab reception. Since chemoradiotherapy is a prerequisite of Durvalumab in the medical guidelines, the mediator models were chained to the outcome model through eligibility. The sum of time-up-to-eligibility and time-up-to-Durvalumab reception (or censoring) constituted the time-to-Durvalumab since diagnosis, which is the focus of this study.

### 2.7.6 Confounder significance

We evaluated the significance of the effect of SES on Durvalumab across diagnosis years. To do so, we refitted the chemotherapy, radiotherapy and Durvalumab models without the effect modification term (i.e., reduced model) and we compared each of them to their version that includes the effect modification term (i.e., full model). We used Bayes Factors to estimate how much more likely is each version of the model (i.e., full vs. reduced) given the data. (16)

### 2.8 Secondary exposures

Finally, we calculated marginal effects of distance to the closest hospital providing chemotherapy, radiotherapy and Durvalumab and hospital type. We did so similarly to how we operationalized the income. For distance, we created contrasted worlds where every patient was set to 0 kilometer (KM) distance, +1SD or +2SD above 0KM of the distance distribution, for distance to each treatment. For the hospital type, we created and contrasted hypothetical worlds where every patient went to an “academic”, “top clinical” (teaching hospitals) or “general” hospital across the treatment journey, while setting the hospital intercept to that of the average Durvalumab-giving hospital (since hospital type and hospital intercept as related). Throughout these analyses, death was set at the rate of the high income group.

## 3. Results

### 3.1 Descriptives

Table 1 presents the distribution of exposure, mediator, outcome and confounding variables.

**Table 1.** Descriptive statistics of key variables in the study. Statistics are given for the whole sample (upper section) and specifically for those eligible for receiving Durvalumab (lower section). For binary categorical variables, only one level is reported, while for multivariate ones, all levels are reported. “SD” stands for standard deviation, “n” sample.

| **Variable** | **Level** | **Mean (SD) / n (%)** |
|---|---|---|
| *Sample: All patients (N = 9584)* |  |  |
| Age (years) | - | 70.4 (9.5) |
| Distance to chemotherapy hospital (km) | - | 12.8 (15.7) |
| Distance to radiotherapy hospital (km) | - | 22.7 (20.8) |
| Sex | Female | 4132 (43.1%) |
| WHO performance status | 0 | 3162 (33%) |
|  | 1 | 3952 (41.2%) |
|  | 2 | 1588 (16.6%) |
|  | 3 | 764 (8%) |
|  | 4 | 118 (1.2%) |
| Socioeconomic status | High | 2252 (23.5%) |
|  | Low | 3943 (41.1%) |
|  | Medium | 3389 (35.4%) |
| Hospital type of first contact | General | 3437 (35.9%) |
|  | TOP | 5528 (57.7%) |
|  | UMC | 619 (6.5%) |
| Year of diagnosis (first or last half of the year) | 2019a | 787 (8.2%) |
|  | 2019b | 739 (7.7%) |
|  | 2020a | 700 (7.3%) |
|  | 2020b | 813 (8.5%) |
|  | 2021a | 745 (7.8%) |
|  | 2021b | 835 (8.7%) |
|  | 2022a | 824 (8.6%) |
|  | 2022b | 866 (9%) |
|  | 2023a | 832 (8.7%) |
|  | 2023b | 793 (8.3%) |
|  | 2024a | 825 (8.6%) |
|  | 2024b | 825 (8.6%) |
| Chemotherapy | Yes | 5760 (60.1%) |
| Radiotherapy | Yes | 5631 (58.8%) |
| Chemoradiotherapy | Yes | 4615 (48.2%) |
| Durvalumab | Yes | 2461 (25.7%) |
| Immunotherapy prior to eligibility | Yes | 238 (2.5%) |
| Death | Yes | 4397 (45.9%) |
| Time to chemotherapy (weeks) | - | 4.6 (2.6) |
| Time to radiotherapy (weeks) | - | 8.8 (5.8) |
| Time to death (weeks) | - | 26.8 (19.6) |
| *Sample: Durvalumab-eligible patients (N = 4446)* |  |  |
| Distance to Durvalumab hospital (km) | - | 13.9 (15.7) |
| EGFR/ALK mutation | Yes | 90 (2%) |
| Durvalumab | Yes | 2461 (55.4%) |
| Death | Yes | 1055 (23.7%) |
| Time to Durvalumab (weeks) | - | 18.9 (5.1) |
| Time to death (weeks) | - | 42.5 (15.7) |

### 3.2 Model fit

Firstly, we tested several functional forms of the models by splitting the data into 70% and 30% of the patients, and we evaluated which functional form generalize the results to hold-out patients. To do this, we fitted the modeling pipeline to 70% of patients and applied it to the rest 30%, held as a test set. We observed similar fits for both the train and the test sets, signifying no gross generalization error (see Appendix).

Secondly, we used 100% of the data to evaluate the fit of the modeling pipeline to the natural course of the data, meaning the observed data without any hypothetical interventions. We looked at two quantities of interest: the time-to-eligibility distribution and the time-to-Durvalumab curve since diagnosis. Although we found no gross model misfit for the time-to-Durvalumab curve, we noticed some partial misfit in the time-to-eligibility distribution related to the bimodality of the empirical data (Figure 3). However, we did not observe any differential goodness-of-fit across the income levels (see Appendix).

**Figure 3.**
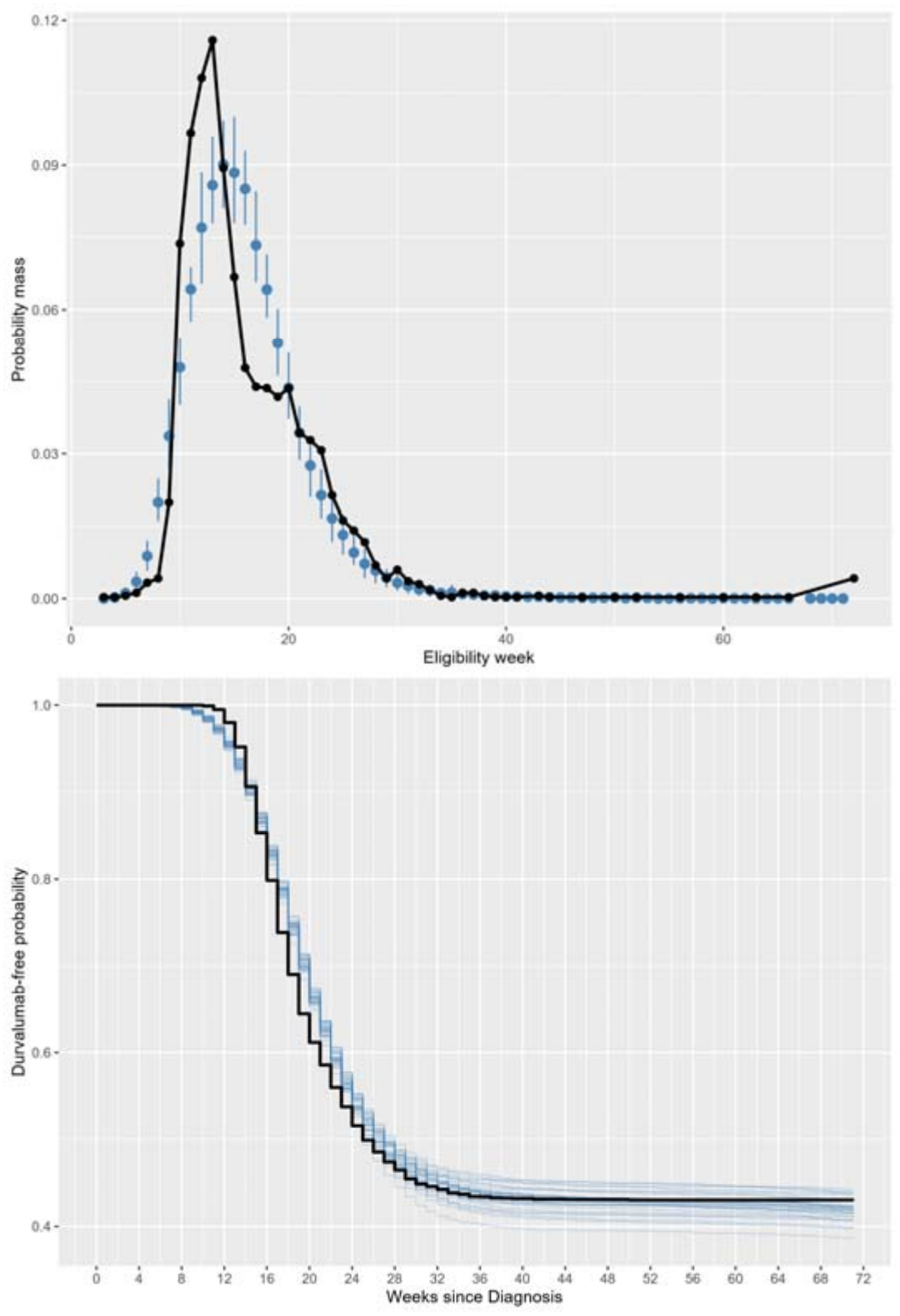
Simulation of the natural course of the data (no hypothetical interventions). Upper panel: eligibility time distribution. Lower panel: time-to-Durvalumab curve for those patients that became eligible. Blue dots/lines indicate simulations, black lines indicate the empirical data.

### 3.3 Total Effect of income and its Decomposition

Table 2 presents the estimands for the TE and its decomposition. We observe a significant difference between the “low” income vs. “medium” income as well as between “low” vs. “high” income. Specifically, the “medium” and “high” income groups received 11% more Durvalumab and about 1-2 weeks on average faster than the “low” income group. The “high” vs. “medium” group difference was not significant. Figure 4 illustrates these result.

**Table 2.** SES effect comparisons and decomposition. Total and Direct effects are estimated, while the Indirect effect is calculated from the other two (REF). “RR”, “RMST” and “CI” stand for “Risk Ratio”, “Restricted Mean Survival Time” a’nd “Confidence Interval”. RRs measure how much more a income group received Durvalumab relative to another. RMST measures the average time difference between two income groups (in weeks). Significant differences are shown in bold.

| **Comparison** | **Estimand** | **Total effect (95% CI)** | **Direct effect (95% CI)** | **Indirect effect (95% CI)** |
|---|---|---|---|---|
| Medium vs low income | RR | **1.11 [1.05, 1.18]** | 1.05 [0.99, 1.10] | **1.06 [1.03, 1.09]** |
|  | RMST difference (in weeks) | **-0.82 [-1.28, -0.29]** | -0.38 [-0.84, 0.04] | **-0.43 [-0.65, -0.17]** |
| High vs low income | RR | **1.11 [1.05, 1.19]** | 1.05 [0.99, 1.12] | **1.05 [1.02, 1.09]** |
|  | RMST difference (in weeks) | **-0.79 [-1.36, -0.25]** | -0.40 [-0.85, 0.12] | **-0.39 [-0.64, -0.12]** |
| High vs medium income | RR | 1.00 [0.94, 1.08] | 1.00 [0.94, 1.07] | 1.00 [0.97, 1.03] |
|  | RMST difference (in weeks) | 0.03 [-0.62, 0.57] | -0.00 [-0.56, 0.49] | 0.03 [-0.20, 0.26] |

**Figure 4.**
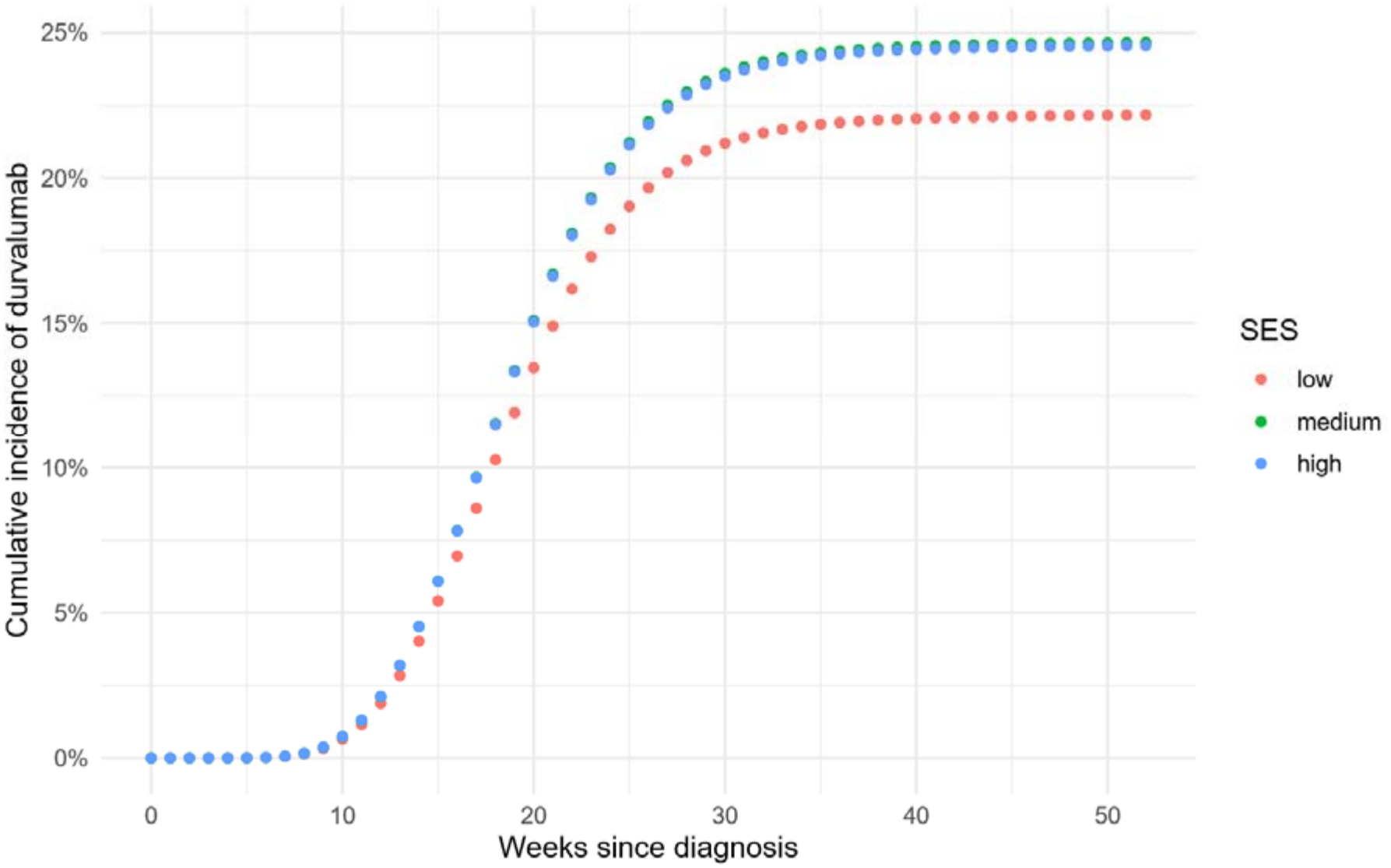
Cumulative incidence curve of Durvalumab reception since diagnosis per income group, stemming from the total effect counterfactual intervention with equalized income effect on mortality. Dots represent averages across simulations.

There seems to be almost equal contribution to the TE from both the DE and ID for both the “low” vs. “high” and the “low” vs. “medium” income comparison, while we did not establish any evidence for any income effect

### 3.4 SES differentials over incidence time

Our results showed overwhelming evidence in favor of the reduced version of the model (all log BFs > 40), indicating overwhelming evidence that the income gap did not improve or worsen across incidence time.

### 3.5 Secondary exposures

We tested the extent to which distance to the closest hospital providing therapy matters. We did not find any distance effect even if patients were set 2 standard deviations (according to each distance distribution) away from the therapy centers (see Table 2). Additionally, no interaction between income and distance was observed (see Appendix).

The effect of type of hospital (General vs top clinical vs academic) was also considered for the reception of Durvalumab. TOP hospitals administered about 15% more Durvalumab than general hospitals (cf. Table 2). A similar magnitude was observed in the data between academic vs general hospitals, but it could not be significantly established. Finally, TOP and academic hospitals showed similar behavior in Durvalumab administration.

**Table 2.** Effects of secondary exposures: type of hospital and distance to the closest hospital. Effects correspond to the entire treatment journey (i.e., no effect decomposition). Hospitals are categorized as “top-clinical” (TOP), “academic” (UMC) and “general”. Distance is categorized as 0 kilometer (KM), or 1, or 2 standard deviations (SDs) higher than 0 KM in each distance distribution. “RR”, “RMST” and “CI” stand for “Risk Ratio”, “Restricted Mean Survival Time” and “Confidence Interval”. Significant differences are shown in bold.

| **Comparisons** | **RMST difference, weeks (95% CI)** | **RR by week 52 (95% CI)** |
|---|---|---|
| *Effect: Type of Hospital* |  |  |
| TOP vs General | -**1.08 [-1.54, -0.48]** | **1.15 [1.09, 1.22]** |
| UMC vs General | -0.95 [-1.94, 0.20] | 1.12 [0.97, 1.28] |
| UMC vs TOP | 0.13 [-0.95, 1.21] | 0.98 [0.85, 1.11] |
| *Effect: Distance to Hospital* |  |  |
| 0 KM vs +1 SD | 0.02 [-0.18, 0.26] | 1.00 [0.97, 1.02] |
| 0 KM vs +2 SD | 0.03 [-0.38, 0.50] | 1.00 [0.94, 1.05] |

## 4. Discussion

In this study, we investigated the effect of income across the whole treatment journey of NSCLC stage III patients from diagnosis until the reception of Durvalumab. Durvalumab after chemoradiotherapy is the recommended treatment pathway for these patients, with chemoradiotherapy being required for Durvalumab eligibility. Given that in the Netherlands Durvalumab has been covered by the national insurance since 2019, and is, in principle, available to all patients irrespective of their income, income-based difference should not exist in principle. To test this, we examined a cohort of NSCLC stage III patients diagnosed within 2019-2024. We used the hypothetical interventions framework with a g-formula to estimate the effect of income across the whole treatment pathway but also decomposed the effect up to Durvalumab eligibility and after it. Our results showed that medium- and high-income patients got Durvalumab 11% more than low-income patients, across the whole study period. income played a role mostly prior to Durvalumab eligibility time (i.e., end of chemoradiotherapy), since most low-income patients who could have gotten Durvalumab simply did not become eligible.

If income would not have played a role for the low-income individuals of our cohort (i.e., had they belonged to the high-income group), 94 patients (CI_95%_ = 31–161 patients) could have received Durvalumab additionally to what we observed in the real-world data. Although most people diagnosed with stage III NSCLC came from the low-income group (41%), the low-income group was the group least likely to follow the recommended treatment path compared to the medium- and high-income groups. These results corroborate international findings: lung cancer particularly affects low-income individuals, and these individuals are those mostly hit by a differential income-based treatment and overall survival. (4) Importantly, our results cannot be attributed to differential mortality due to income, since mortality was equalized among the income groups. Additionally, the influence of potential confounders among the income groups (e.g., patient fragility) was reduced due to the inclusion of relevant proxies (e.g. performance status) in our analysis.

Our study found evidence for higher Durvalumab administration in more specialized hospitals (i.e., in top clinical) as compared to general hospitals. However, this was not established for academic vs. general hospitals, possibly because of statistical power. Academic hospitals are a small minority of all hospitals in the Netherlands. This is in line with previous work that shows differential treatment among specialized vs. general hospitals. (17) However, contrary to previous results (7), our study did not show an effect of distance-to-hospital in treatment reception. This can be due to a variety of reasons: firstly, it may reflect a null effect in the cohort. Secondly, it may stem from different calculations of distance compared to previous publications. Thirdly, it may disappear when controlling for important confounders, which may have been ignored to be controlled for by previous studies.. Future research should clarify this matter in detail.

Our study makes a number of assumptions. Firstly, since it uses baseline income as an indication of income across treatment time, it assumes that there is no significant income change within patients over time. This implies no time-dependent confounding between past and future income. Secondly, it assumes that baseline health fragility measures (such as performance status) adequately capture the patient’s health coursethrough time.. Thirdly, it assumes that our area-based income categorizations adequately reflect the personal income situation. Additional, our study makes three causal inference assumptions that need to hold for our estimates to reflect true underlying causal realities: (i) we adjusted for all relevant confounding variables (exchangeability), (ii) all income groups can potentially go through all possible treatment pathways defined in our study and anyone could belong to any of the three exposure groups (positivity), and (ii) counterfactual intervention in our simulation is consistent with an actual intervention in the real world (consistency). We discuss these assumptions in the appendix in more detail.Our study has a number of strengths. First of all, it uses a large sample size of about nine and a half thousand patients. Secondly, we considered one of the two major treatment paths for stage III NSCLC in the Netherlands (the other being surgery of resectable tumor). Given that non-invasive approaches, such as radiotherapy and immunotherapy, are becoming more and more popular in the treatment of lung cancer in the Netherlands (18), the present study is timely and significant. Thirdly, we go beyond descriptive studies by considering the data generative mechanisms for the potential treatment pathways of patients.

Nethertheless, our study has a number of limitations. Firstly, our models do not capture some portion of eligibility distribution in the natural course, specifically a bimodality of the empirical density (cf. Figure 3). This can be due to different versions of chemoradiotherapy that we did not explicitly model (i.e., sequential vs. concurrent chemoradiotherapy), which, in turn, can delay Durvalumab eligibility. Possibly, income before Durvalumab eligibility could influence the type of chemoradiotherapy, something which needs to be examined by future research. Secondly, we did not explicitly model the outcome of therapies or their proxies, such as sudden type of chemotherapy switches. Differential outcomes of therapies can also divert patients from the recommended treatment pathway, and they can also be affected by the prior income distribution. Future research should test this as a potential income mediation mechanism. Thirdly, our results are not informative regarding the alternative treatment pathway of NSCLC stage III (i.e., surgery), which the minority of cancer patients followed. Fourthly, we used a location-based income variable (based on postal code) and not the directly declared income of individuals, and therefore our income variable is only a proxy to the actual patients’ income.

Income is part of what is sometimes called “socio-economic position”, which is an even more complex social construct, that can include wealth (or passive income), education, health literacy or other social capital. These aspects of socioeconomic position can shape each other in meaningful ways: one’s income can influence where a person lives, which education they follow, which circle of friends they have, and vice versa. Research on socio-economic position should go beyond income or income-based measures, and it should examine how different socioeconomic position variables interact in order to shape patient treatment trajectories.

Our study is in line with a long strain of literature that shows how income inequalities affect all aspects of cancer: from incidence, diagnosis, treatment selection, up to overall survival. (5,19,19–23) Specifically regarding immunotherapy in lung cancer, lower receipt has been correlated with lower education and income in the past. Public health policy in the Netherlands should examine the root causes of these social disparities more deeply and address them so that every social group receive appropriate care.

## Data Availability

Data are not directly available, but need to be requested from Integraal Kankercentrum Nederland (IKNL) through a formal application procedure (www.iknl.nl)

## 5. Acknowledgements

We would like to thank the Clinical Data Science team of IKNL and the KIK meeting of Amsterdam UMC for feedback in this work.

